# From Definitions to Validation: A Practical Approach to LLM-Based Social Determinants of Health Extraction

**DOI:** 10.64898/2026.12.17.26370776

**Authors:** Andrea T. Fisher, Benjamin C. Liu, Anoushka Lakshmi, Raigan Traylor, Richard Gaus, Akshay S. Chaudhari, Shipra Arya, Katherine E. Hekman, Elizabeth L. George

**Author notes:** Corresponding author: Andrea Fisher. Co-first authors (Andrea T. Fisher, Benjamin C. Liu).

## Abstract

**Objective:** Social determinants of health (SDOH) impact patient health outcomes across diseases but are often described in unstructured clinical notes, making them difficult to capture at scale. We compared SDOH extraction accuracy with two LLM ensemble methods: council and judge.

**Methods:** Clinical notes from 4158 patients were processed with LLMs to extract presence/absence of five adverse SDOH from clinical notes: housing instability, food insecurity, transportation barriers, financial stress, and social isolation. The council consisted of Anthropic Claude Sonnet 4.6, OpenAI GPT-5.2, Google Gemini 2.5 Pro, Google Gemma 4 (2B), Qwen2.5 (7B), LLaMA 3.1 (8B), and Mistral 7B using majority vote for each SDOH category, and the judge used Qwen2.5 outputs (most accurate small model) and judged by GPT-5.2 (most accurate large model). A random sample of 300 notes and outputs were analyzed for accuracy, precision, recall, and F_1_.

**Results:** Council and judge accuracy were 95.4% and 96.9%, with micro F1 of 62.3% and 64.6% and macro F1 of 67.5% and 67.1%, respectively. Standalone GPT-5.2 achieved 97.0% accuracy, 75.1% micro F1, and 77.3% macro F1; only its micro-F1 advantage over the council remained significant after Bonferroni correction. Qwen2.5 was the most accurate small model (93.9%).

**Discussion:** Ensembles did not demonstrate superiority over standalone GPT-5.2. High accuracy masked challenges detecting uncommon positive findings.

**Conclusions:** Literature-informed prompting and blinded validation offer a practical approach to adapting LLM-based SDOH extraction to new datasets.

## Introduction

Social determinants of health (SDOH) encompass patient factors beyond medical concepts and comorbidities that often have a significant impact on clinical outcomes and include elements of daily life including housing, transportation, and access to resources.^1^ Past research has demonstrated the impact of these variables in domains from cardiovascular disease^2^ to cancer,^3^ but prior to the advent of natural language processing (NLP) and artificial intelligence (AI) techniques, research on SDOH either required manual extraction of variables from patient charts or reliance on heuristic variables such as zip code or health insurance type.^4,5^ Diagnosis codes for certain social determinants were introduced recently, although these are not always used reliably.^6,7^

Large language models (LLMs) hold promise for a variety of clinical research applications and have been shown to accurately summarize and extract diverse sets of clinical variables.^8-14^ Because SDOH are often captured in unstructured clinical notes and can be labor-intensive to extract at scale, there has been interest in leveraging AI to capture these important risk factors. Prior approaches have utilized natural language processing^15^ and LLMs^16^ to extract SDOH. Although LLMs fine-tuned to identify SDOH in clinical notes outperformed older iterations of frontier models, these methods are vulnerable to worse out-of-distribution performance.^17^ No research has previously evaluated LLM ensemble approaches for SDOH extraction.

Here, we perform the first evaluation of two multi-LLM configurations, a seven LLM council and a two LLM extractor-judge, for extracting SDOH from clinical notes. Five subcategories of SDOH are included: housing instability, food insecurity, transportation barriers, financial stress, and social isolation. No model weight finetuning is performed, allowing us to assess what performance can be expected from general-purpose models with a robust prompting strategy but without additional training on institution-specific data. Given our team’s clinical context as vascular surgeons, we use clinical notes from patients who have undergone revascularization, in anticipation of downstream tasks analyzing the impact of SDOH on post-revascularization outcomes. We aim to provide replicable prompts and pathways for SDOH extraction from any set of clinical notes, such that subsequent investigators may select and easily adapt the method that best matches their computational, financial, privacy, and accuracy constraints.

## Methods

### Dataset

We queried our institution’s electronic health record research database (Stanford STARR) for patients who underwent revascularization between January 2006 and January 2026. To identify patients, we used CPT codes corresponding with lower extremity revascularization procedures, both open and endovascular (see appendix for list). All clinical notes and demographic information were retrieved for each patient. Institutional review board approval was obtained from our institution (Stanford University, IRB reference number 86554).

### LLM use and data privacy

Our institution offers access to a variety of frontier models approved for use with PHI (Stanford SecureGPT). The SecureGPT API was used to run all described LLM queries with PHI-compliant versions of Anthropic Claude Sonnet 4.6,^18^ OpenAI GPT-5.2,^19^ and Google Gemini 2.5 Pro.^20^ For small models, we ran Google Gemma 4 (gemma-4-E2B-it),^21^ Qwen2.5 (Qwen2.5-7B-Instruct-AWQ),^22^ LLaMA 3.1 (Meta-Llama-3.1-8B-Instruct-AWQ-INT4),^23^ and Mistral 7B (Mistral-7B-Instruct-v0.3-AWQ)^24^ on a local PHI-compliant computing cluster. Data was stored and processed on a machine encrypted for use with PHI.

### Variable extraction pipeline

We investigated five categories of SDOH: housing instability, food insecurity, transportation barriers, financial stress, and social isolation. The Gravity Project^25^ SDOH specifications were used to develop our keyword matches and variable extraction prompts. Each step using an LLM was validated by expert review (A.L., R.T., A.T.F.) of a subset of outputs.

Data extraction began with clinical note processing. We first used a text-matching approach to filter for any note that contained at least one of the following relevant substrings.

- Housing, homeless, evict, shelter, transitional, couch surfing, living in car, section 8, motel
- Food, snap, EBT, meals, hunger, soup kitchen
- Transportation, ride assistance, transit, car
- Financial, cost, bills, utilit, disability, unemployment, job, income, afford
- Alone, isolat, lonel, burden, social

Notes containing none of the substrings above were discarded. We then analyzed each remaining note with GPT-5.2 to determine if it was positive or negative for housing instability, food insecurity, transportation barriers, financial stress, or social isolation (Appendix).

### LLM Council

Each note flagged positive for SDOH discussion was passed to seven different LLMs, each of which assigned a binary output for each of the five SDOH categories. The same prompt was used for each LLM, containing definitions adapted from the Gravity Project SDOH data element specifications.^25^ We also refined the prompt with specific exclusion criteria based on review of incorrect preliminary outputs from an earlier version of the prompt (Appendix). We treated each LLM output as a “vote” for a particular variable, and the final council outputs for each SDOH from each note were decided by simple majority.

### LLM Judge

We determined which LLMs to use for the judge setup by evaluating individual LLM outputs for the council on 100 randomly selected notes. Accuracy across SDOH dimensions was used to select one large LLM and one small LLM. We found highest accuracy for Qwen2.5 and GPT-5.2 (Table 1), and so GPT-5.2 was used to judge Qwen2.5 outputs. We passed the clinical note and corresponding Qwen2.5 output to GPT-5.2, with instructions to evaluate Qwen2.5’s outputs and correct them if necessary. Similar to the council prompt refinement process, the prompt for the LLM judge was developed after inspecting preliminary outputs and formulated to mitigate consistently observed errors.

**Table 1.** LLM constituent model accuracies from a sample of 100 notes. Highest constituent model accuracies per SDOH variable are bolded.

| **Individual model** | **Housing** | **Food** | **Transportation** | **Financial** | **Social** |
|---|---|---|---|---|---|
| ***Small LLMs*** |  |  |  |  |  |
| Gemma 4 | 93.0% | 86.0% | 92.0% | 94.0% | 89.0% |
| LLaMA 3.1 | 96.0% | 95.0% | 92.0% | 92.0% | 90.0% |
| Mistral 7B | **99.0%** | 94.0% | 81.0% | 79.0% | 83.0% |
| Qwen2.5 | 98.0% | **99.0%** | 92.0% | 93.0% | **91.0%** |
| ***Large LLMs*** |  |  |  |  |  |
| Gemini 2.5 Pro | **99.0%** | **99.0%** | 92.0% | 87.0% | 72.0% |
| Claude Sonnet 4.6 | 93.0% | 97.0% | 97.0% | **96.0%** | 80.0% |
| GPT-5.2 | **99.0%** | **99.0%** | **98.0%** | **96.0%** | **91.0%** |

### Council and Judge Validation

For final evaluation, a 300-note random sample was taken such that each note came from a distinct patient and each patient was not included in the 100-note sample used to select the judge setup LLMs. An answer key was created in a blinded manner by reviewing each note and assigning a score for each SDOH dimension using the Gravity Project SDOH definitions. Individual LLM responses were then compared against the answer key, yielding accuracy scores for each LLM for each SDOH category. We also compared council and judge outputs against the answer key for this 300-note sample.

### Statistics

Accuracy, precision, recall, and F1 scores were calculated for the council, judge, and best performing single LLM. Macro F1 was calculated as the unweighted mean of the five SDOH category-specific F1 scores, whereas micro F1 was calculated by pooling true positives, false positives, and false negatives across all 1,500 note-category predictions. Differences in accuracy and F1 scores were evaluated using 100,000 paired note-level bootstrap resamples. All five SDOH labels were retained together for each sampled note, and the same notes were sampled across systems. We performed three pairwise system comparisons for each of six accuracy measures and seven F1 measures, yielding 39 comparisons. To control the family-wise error rate at 5%, we applied a Bonferroni correction and calculated 99.8718% bootstrap percentile confidence intervals for each difference. Differences were considered statistically significant when the adjusted confidence interval excluded zero. Undefined F1 values were assigned zero. All analyses were performed in Python.

## Results

Using CPT codes, we initially identified 4821 candidate charts with 2,275,709 total clinical notes. This cohort was 40% female, with average age at index revascularization of 67.9 years (SD: 15.8 years). After text-matching, 608,759 notes remained. LLM filtration for relevant SDOH-containing notes yielded 144,459 notes from 4158 unique patients. Manual validation for a subset of 100 positive and 100 negative notes from this stage demonstrated that 34/100 positive notes were truly positive (positive predictive value = 34%), and 100/100 negative notes were truly negative (negative predictive value = 100%) (Figure 2).

**Figure 1.**
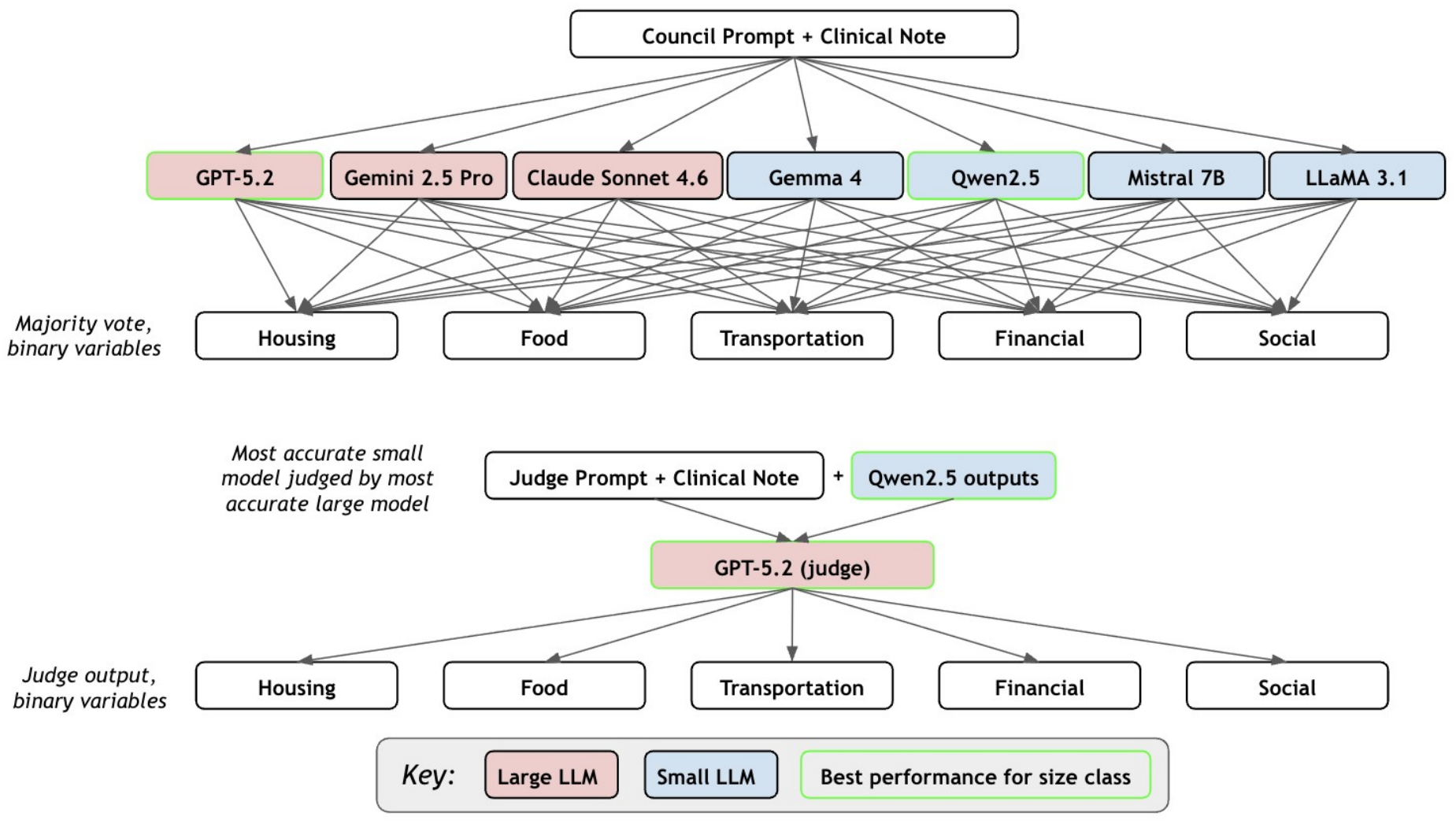
Council and judge configurations for SDOH variable extraction. Each setup yielded a final binary value for each SDOH variable for each clinical note.

**Figure 2.**
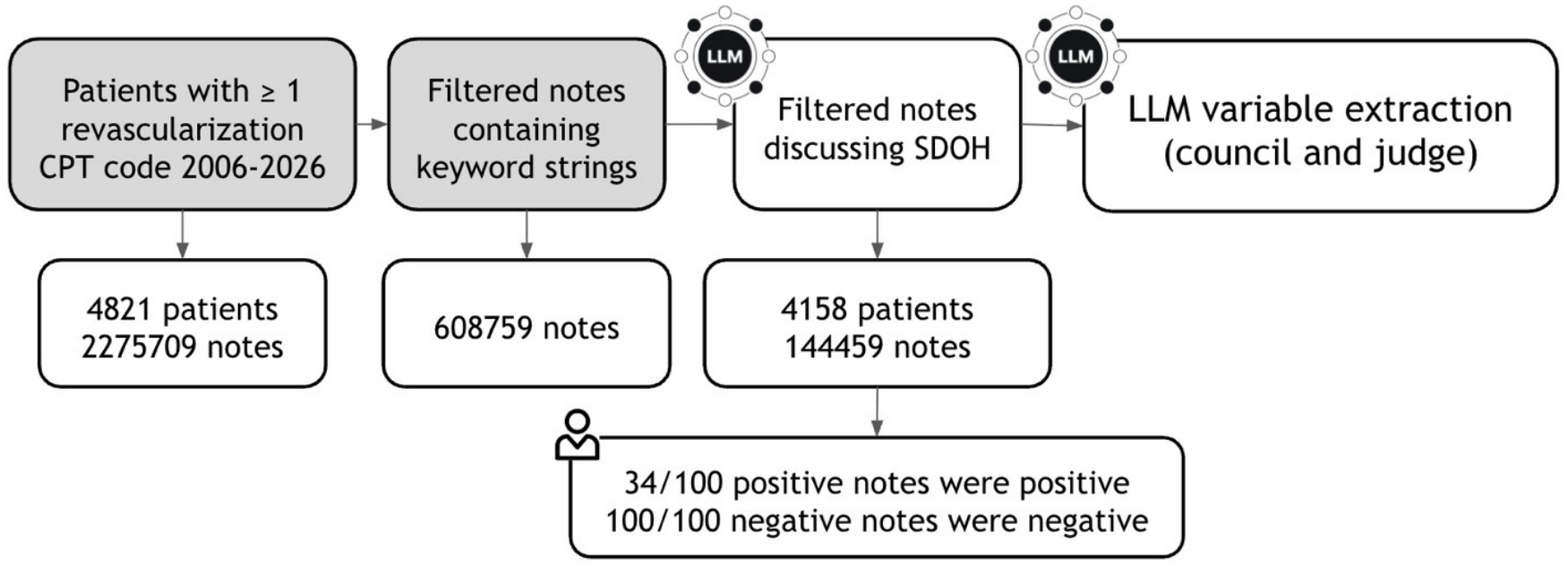
Clinical note preprocessing for extraction, including validation of LLM note filtering step.

Seven LLMs were used to extract SDOH from the 144,459 notes that were flagged positive, using the council rubric prompt. A random sample of 300 notes were reviewed in a blinded manner to create an answer key; per-variable accuracy, precision, recall, and F_1_ score were then calculated. The answer key identified 9/300 notes (3.0%) as positive for housing, 6/300 (2.0%) for food, 11/300 (3.7%) for transportation, 28/300 (9.3%) for financial, and 21/300 (7.0%) for social. Overall council accuracy was 95.4% (unadjusted 95% CI: 94.3%–96.4%), with 1,431/1,500 predictions correct. The most accurate small model was Qwen2.5 (housing: 98.0%, food: 98.7%, transportation: 91.7%, financial: 91.7%, social: 89.3%; overall: 93.9%), and the most accurate large model was GPT-5.2 (housing: 98.7%, food: 99.3%, transportation: 98.0%, financial: 95.3%, social: 93.7%; overall: 97.0%). Council accuracy was highest for housing (99.0%); GPT-5.2 accuracy was highest for all other variables. Council recall was 100.0% for transportation, 88.9% for housing, 83.3% for food, 71.4% for financial, and 61.9% for social, while precision ranged from 39.4% for social to 80.0% for housing (Table 2).

**Table 2.**
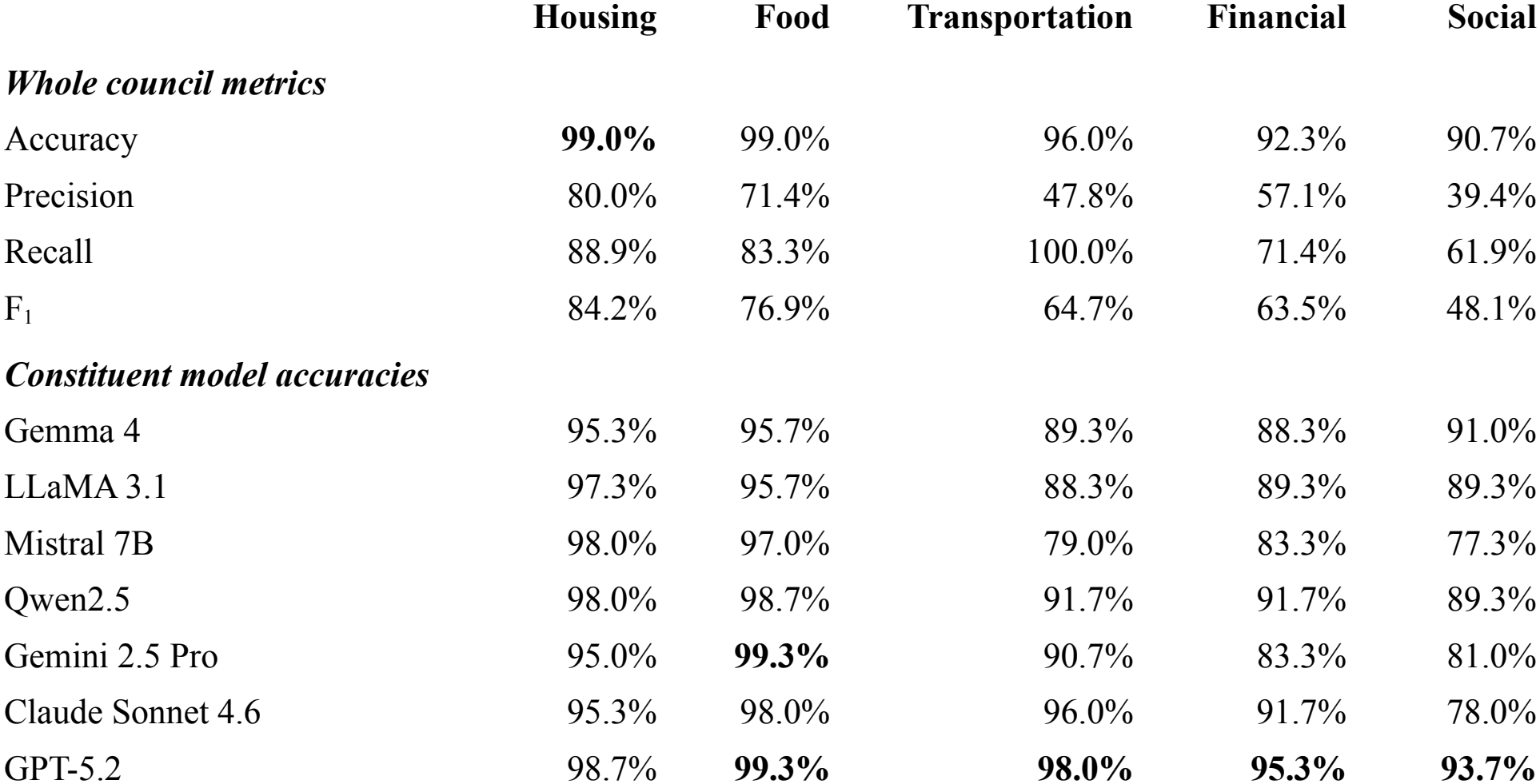
LLM whole council performance metrics and constituent model accuracies. Highest constituent model accuracies per SDOH variable are bolded.

In the 100-note model-selection sample, Qwen2.5 achieved the highest overall accuracy among the small models and GPT-5.2 achieved the highest overall accuracy; these models were therefore used for the LLM judge configuration. Following judging, overall accuracy increased from 93.9% to 96.9% (unadjusted 95% CI: 96.0%–97.8%), with 1,454/1,500 predictions correct across the 300-note validation sample. Accuracy and F1 improved across all five categories, including food insecurity, for which F1 increased from 66.7% to 72.7% (Table 3). Judge macro F1 was 67.1% (unadjusted 95% CI: 54.3%–75.7%), and micro F1 was 64.6% (55.2%–73.0%).

**Table 3.** Qwen2.5 alone vs. Qwen2.5 + judge GPT-5.2 accuracy, precision, recall, and F_1_. GPT-5.2 answer flips are where the original Qwen2.5 output was changed by GPT-5.2 judge, categorized by whether the flip was correctly made or incorrectly made, and whether the value was changed from 0 to 1 (GPT-5.2 caught an unidentified SDOH in the note) or from 1 to 0 (GPT-5.2 deemed a Qwen2.5 output to be an over-interpretation).

|  | **Housing** | **Food** | **Transportation** | **Financial** | **Social** |
|---|---|---|---|---|---|
| ***Accuracy*** |  |  |  |  |  |
| Qwen2.5 alone | 98.0% | 98.7% | 91.7% | 91.7% | 89.3% |
| Qwen2.5 + GPT-5.2 judge | 99.0% | 99.0% | 97.3% | 94.0% | 95.3% |
| ***Precision*** |  |  |  |  |  |
| Qwen2.5 alone | 71.4% | 66.7% | 28.1% | 66.7% | 23.8% |
| Qwen2.5 + GPT-5.2 judge | 75.0% | 80.0% | 66.7% | 77.8% | 81.8% |
| ***Recall*** |  |  |  |  |  |
| Qwen2.5 alone | 55.6% | 66.7% | 81.8% | 21.4% | 23.8% |
| Qwen2.5 + GPT-5.2 judge | 100.0% | 66.7% | 54.5% | 50.0% | 42.9% |
| ***F<sub>1</sub>*** |  |  |  |  |  |
| Qwen2.5 alone | 62.5% | 66.7% | 41.9% | 32.4% | 23.8% |
| Qwen2.5 + GPT-5.2 judge | 85.7% | 72.7% | 60.0% | 60.9% | 56.2% |
| ***GPT-5.2 Answer Flips*** |  |  |  |  |  |
| Correct | 5 | 3 | 21 | 10 | 22 |
| Incorrect | 2 | 2 | 4 | 3 | 4 |
| 0 -> 1 | 6 | 2 | 1 | 11 | 8 |
| 1 -> 0 | 1 | 3 | 24 | 2 | 18 |

The largest accuracy gains occurred in transportation (91.7% to 97.3%) and social (89.3% to 95.3%), where GPT-5.2 removed 21 and 16 false-positive labels, respectively. However, transportation recall decreased from 81.8% to 54.5%, indicating that improved precision came at the cost of additional missed positives. Across all categories, the judge corrected 61 Qwen2.5 errors and introduced 15 new errors, reducing the total number of incorrect predictions from 92 to 46.

We compared accuracy and F_1_ scores across the council, judge, and standalone GPT-5.2 using paired bootstrap resampling of the 300 validation notes, representing 1,500 note-category predictions per system. Standalone GPT-5.2 achieved an overall accuracy of 97.0%, compared with 95.4% for the council and 96.9% for the Qwen2.5 + GPT-5.2 judge; no differences in overall accuracy reached significance. Micro F1 was 75.1% for GPT-5.2, compared with 62.3% and 64.6%, respectively, and macro F1 was 77.3% for GPT-5.2, compared with 67.5% and 67.1%. After Bonferroni correction across 39 comparisons, only the micro-F1 advantage of standalone GPT-5.2 over the council remained statistically significant, with a difference of 12.8 percentage points (adjusted confidence interval, 1.5–25.7). No other accuracy or F1 differences between standalone GPT-5.2 and either configuration remained statistically significant (Table 4).

**Table 4.** Performance of the council, judge, and standalone GPT-5.2 on the 300-note validation sample. Pairwise differences and confidence intervals are expressed in percentage points. Confidence intervals were estimated using 100,000 paired note-level bootstrap resamples with Bonferroni correction for 39 comparisons. Statistically significant differences are bolded.

| **Metric** | **Council** | **Judge** | **GPT-5.2 alone** | **Council - Judge<br>(adjusted CI)** | **GPT - Council<br>(adjusted CI)** | **GPT - Judge<br>(adjusted CI)** |
|---|---|---|---|---|---|---|
| ***Accuracy*** |  |  |  |  |  |  |
| Housing | 99.0% | 99.0% | 98.7% | 0.0<br>(-1.7 to +1.7) | -0.3<br>(-2.3 to +1.7) | -0.3<br>(-1.7 to 0.0) |
| Food | 99.0% | 99.0% | 99.3% | 0.0<br>(-2.3 to +2.3) | +0.3<br>(-1.3 to +2.3) | +0.3<br>(0.0 to +1.7) |
| Transportation | 96.0% | 97.3% | 98.0% | -1.3<br>(-5.7 to +2.7) | +2.0<br>(-0.7 to +5.3) | +0.7<br>(-2.0 to +3.3) |
| Financial | 92.3% | 94.0% | 95.3% | -1.7<br>(-6.7 to +3.3) | +3.0<br>(-0.7 to +7.3) | +1.3<br>(-3.3 to +6.0) |
| Social | 90.7% | 95.3% | 93.7% | -4.7<br>(-10.3 to +0.7) | +3.0<br>(-2.3 to +8.3) | -1.7<br>(-7.0 to +3.3) |
| Overall | 95.4% | 96.9% | 97.0% | -1.5<br>(-3.3 to +0.2) | +1.6<br>(0.0 to +3.1) | +0.1<br>(-1.5 to +1.6) |
| ***F1*** |  |  |  |  |  |  |
| Housing | 84.2% | 85.7% | 81.8% | -1.5<br>(-38.9 to +30.0) | -2.4<br>(-40.0 to +35.0) | -3.9<br>(-26.3 to 0.0) |
| Food | 76.9% | 72.7% | 83.3% | +4.2<br>(-63.3 to +88.9) | +6.4<br>(-42.9 to +66.7) | +10.6<br>(0.0 to +100.0) |
| Transportation | 64.7% | 60.0% | 76.9% | +4.7<br>(-45.1 to +58.1) | +12.2<br>(-15.0 to +42.8) | +16.9<br>(-22.2 to +68.9) |
| Financial | 63.5% | 60.9% | 78.8% | +2.6<br>(-27.4 to +34.7) | +15.3<br>(-1.4 to +37.0) | +17.9<br>(-9.1 to +49.8) |
| Social | 48.1% | 56.2% | 65.5% | -8.1<br>(-47.2 to +32.6) | +17.3<br>(-8.1 to +45.7) | +9.2<br>(-27.6 to +49.0) |
| Micro F1 | 62.3% | 64.6% | 75.1% | -2.3<br>(-19.6 to +13.9) | **+12.8<br>(+1.5 to +25.7)** | +10.5<br>(-4.4 to +26.2) |
| Macro F1 | 67.5% | 67.1% | 77.3% | +0.4<br>(-18.0 to +21.8) | +9.8<br>(-3.6 to +24.8) | +10.2<br>(-3.4 to +31.2) |

## Discussion

The council, judge, and standalone GPT-5.2 achieved overall accuracies of 95.4%, 96.9%, and 97.0%, respectively. Standalone GPT-5.2 had the highest micro and macro F1 scores, at 75.1% and 77.3%, compared with 62.3% and 67.5% for the council and 64.6% and 67.1% for the judge. Housing had the highest category-specific F1 for both the council and judge, whereas social had the lowest F1 across all three approaches. Food insecurity also yielded relatively high F1 scores, although the presence of only six positive notes limits confidence in this finding. After Bonferroni adjustment across 39 comparisons, only GPT-5.2’s micro-F1 advantage over the council remained statistically significant. No council–judge differences or differences between standalone GPT-5.2 and the judge remained significant. These findings suggest that neither majority voting nor sequential judging consistently improved upon the strongest individual model, while underscoring the importance of evaluating positive-label detection alongside overall accuracy.

While individual model performance will change as LLMs evolve, this study’s broader contribution is a practical demonstration of an easy-to-adapt, literature-informed LLM process for accurate SDOH extraction. Established SDOH definitions provided the foundation for the prompts, while review of recurring classification errors informed explicit exclusions and judge-specific instructions. Blinded validation then demonstrated both the gains and remaining limitations of these configurations, highlighting the importance of assessing precision, recall, and F1 when positive examples are uncommon. A central finding was that additional complexity did not consistently improve extraction: combining models through majority voting or sequential judging did not establish a clear advantage over the strongest individual model. As LLMs evolve, these observations remain relevant to researchers deciding how to develop and evaluate extraction systems for their own clinical datasets. The study demonstrates how domain definitions, targeted error review, and empirical comparison can inform those decisions, while underscoring that performance must be demonstrated for the complete configuration rather than inferred from model capability or ensemble design alone.

The need for more complete, large-scale SDOH capture remains pressing, and adaptable LLM-based extraction methods could help address this gap across clinical datasets. Studies across major health systems show that formal SDOH coding remains exceptionally low, typically capturing only a tiny fraction of the actual social risks present in patient populations.^26^ This underutilization is in part due to the lack of financial incentives for clinicians to log SDOH as standard ICD-10 Z-codes are used primarily for billing and administrative tracking and not always tied to direct medical reimbursements. Guevara et al. found that ICD-10 codes capture a mere 2% of patients with adverse SDOH,^16^ leaving significant room for improvement with extraction methods that leverage unstructured data.

Although general purpose frontier models have begun to outperform clinically fine-tuned LLMs on most medical tasks,^9,27-29^ previous approaches in SDOH extraction found greater success with fine-tuned LLMs. Guevara et al. found that fine-tuned Flan-T5 XL and XXL outperformed GPT-3.5/GPT-4 to classify six SDOH categories (employment, housing, transportation, parental status, relationship, and social support) with best macro F_1_ score of 71%.^16^ Keloth et al. developed an instruction-tuned LLaMA model for SDOH extraction, finding macro F_1_ scores ranging from 53% to 79%.^17^ In our study, macro F_1_ scores were comparable to both prior results, ranging from 67.1% to 77.3%. Unlike Guevara et al. and Keloth et al., who conducted their SDOH-extraction experiments on individual, annotated sentences,^16,17^ we obtain similar macro F_1_ scores on whole clinical notes. Prompt-based approaches have also been explored: SDoH-GPT used few-shot GPT-3.5/GPT-4 with contrastive examples to reduce annotation cost while maintaining high agreement with human labels,^30^ Ramachandran et al. tested few-shot prompting with GPT-4,^31^ and other work has used zero-shot prompts with GPT-3.5 to extract social and family history.^32^ Across this body of work, however, extraction has been performed by a single model at a time. Ours is the first study to evaluate whether an ensemble of multiple general-purpose LLMs affects extraction accuracy for SDOH.

Our results also suggest that model selection can be tailored to institutional resources, privacy requirements, and cost. Qwen2.5 was the most accurate small model and can be deployed locally by systems without access to PHI-approved frontier models, whereas researchers with access to multiple approved models may prefer to test several large LLMs to select the one with highest accuracy/F1 for their use case. None of the tested approaches required model fine-tuning or extensive software engineering, supporting adaptation across clinical research settings. Costs are institution-specific and rapidly changing: this study incurred no model-use charges because our institution had not yet introduced pricing. Under gateway rates introduced after the study ($1.50-$5 per million input tokens), processing approximately 144,000 notes with Claude Sonnet 4.6 or GPT-5.2 would have cost approximately $700. Fixed-cost enterprise services approved for PHI processing later became available at our institution. These evolving access, privacy, and payment structures will shape adoption.

Several limitations should be considered. Validation was limited to 300 notes from distinct patients within a single institutional cohort, and positive examples were uncommon, particularly for housing instability and food insecurity, resulting in imprecise category-specific performance estimates. The answer key was based on a single reviewer’s blinded assessment, and inter-rater reliability was not evaluated. Despite incorporating specific exclusions into the council prompt, false-positive classifications remained a concern. We therefore included explicit instructions in the judge prompt to scrutinize potential overcalls. Relative to Qwen2.5 alone, the judge achieved higher precision, accuracy, and F1 across all five SDOH categories, with improved recall for housing, financial stress, and social isolation. However, this approach worsened recall for transportation barriers. Investigators using our approach to extract SDOH from their own datasets should therefore be aware of the initial tendency towards SDOH overestimation and performance discrepancies on different categories of variables. Prompt engineering can help modify an LLM’s sensitivity/specificity, although categories with more objective definitions (homelessness) will tend to be more accurate than categories with more nebulous evidence (social isolation, financial stress).

## Conclusion

General-purpose LLMs can support SDOH extraction from clinical notes through literature-informed prompting and dataset-specific validation. Council and judge configurations achieved high accuracy, but neither demonstrated an advantage over standalone GPT-5.2, whose micro F1 significantly exceeded that of the council after multiple-comparison adjustment. Qwen2.5 was the most accurate small model evaluated and offers an option for local deployment when institutional data-governance requirements favor on-premises processing, although its extraction performance requires careful validation. This study provides a practical example of prompt refinement and ensemble evaluation that can inform efforts to identify SDOH documented in unstructured EHR data and expand research on their relationships with clinical outcomes.

## Supporting information

Supplemental Appendix - CPT Codes and LLM Prompts

## Data Availability

The clinical data underlying this study cannot be shared due to institutional restrictions.

