## Supplemental Appendix - CPT Codes and LLM Prompts for "From Definitions to Validation: A Practical Approach to LLM-Based Social Determinants of Health Extraction"

##### Revascularization CPT codes used for patient identification:

37220, 37221, 37222, 37223, 37224, 37225, 37226, 37227, 37228, 37229, 37230, 37231, 37232, 37233, 37234, 37235, 35371, 35537, 35538, 35539, 35540, 35548, 35637, 35638, 35641, 35646, 35647, 35521, 35533, 35558, 35563, 35565, 35621, 35623, 35654, 35661, 35663, 35665, 35556, 35566, 35570, 35571, 35583, 35585, 35587, 35656, 35666, 35671, 35331, 35351, 35355, 35361, 35363, 35372, 35302, 35303, 35304, 35305, 34201, 34203, 37184, 37211

These codes were initially tried but not found in the EHR database: 35582, 35651, 35541, 35546, 35549, 35551

##### LLM note filtration for relevant SDOH discussion, using GPT-5.2

Prompt: “you are a medical research assistant reading clinical notes to determine if they contain any information on a social risk factor, including housing instability, food insecurity, transportation barriers, financial stress, or social isolation. Deliver the answer in two parts separated by a comma: 0 or 1 for no social risk factor included or at least one social risk factor included, and then either "None" if no social risk factors or a description of which social risk factor(s) are present. Examples: 0, None; 1, housing instability; 1, transportation barriers and financial stress. Do not add any additional text. Format it exactly as shown.”

### LLM council variable extraction prompt, used for each constituent LLM:

RUBRIC_BLOCK = """Use these SDOH category definitions aligned to the Gravity Project SDOH data element specifications:

**housing -** Includes unstable housing (currently consistently housed but experiencing any of the following circumstances in the last 12 months: behind on rent or mortgage, 3 or more relocations, housing cost burden, homelessness, or risk of eviction), sheltered homelessness (because of economic difficulties, currently living in a shelter, motel, temporary or transitional living situation, scattered-site housing, or not having a consistent place to sleep at night), unsheltered homelessness (residing in a place not meant for human habitation, such as cars, parks, sidewalks, abandoned buildings, on the street), and inadequate housing (housing does not meet habitability standards).

**food -** Uncertain, limited, or unstable access to food that is adequate in quantity and in nutritional quality, culturally acceptable, and safe and acquired in socially acceptable ways. Includes running out of food, inability to afford balanced meals, food pantry reliance, skipping meals because of cost.

**transportation -** Uncertain, limited, or no access to safe, reliable, accessible, affordable, and socially acceptable transportation infrastructure and modalities necessary for maintaining one’s health, well-being, or livelihood. Includes missing appointments due to lack of ride, inability to afford transit, no vehicle access affecting care or daily function.

**financial -** difficulty fully meeting current and/or ongoing financial obligations and/or not feeling secure in their financial future. Includes inability to afford medications, utilities, or basic needs; recent job loss; insurance lapse affecting care.

**social -** Includes social isolation (objectively being alone, having few relationships, or infrequent social contact), loneliness (subjectively feeling alone, the discrepancy between one’s desired level of connection and one’s actual level), lack of social support (perceived availability of resources (e.g., informational, tangible, emotional) from others). Patients’ care may be affected by not having assistance at home with ADLs or complying with care instructions (medication administration, daily wound care).

Here are some examples of details that should NOT count as SDOH. Changes in dietary intake due to medical condition (such as NPO diet status, tube feeds, TPN) should not be flagged as food insecurity. Living in a nursing home due to disability/medical status does not count as housing instability. Patients who require help driving/walking/completing ADLs due to medical status/disability may not necessarily have transportation insecurity, unless it is documented that they have difficulty finding the assistance they require. Simple mention of cost of services doesn’t count as financial strain. Reliance on a caregiver for help with ADLs doesn’t count as social isolation, unless someone’s assistance/caregiving needs are not being fully met or are met with difficulty.

Label a category 1 only when the note contains evidence matching one of the above. Do not label based on demographic proxies (e.g., age alone, insurance type alone).

"""

COUNCIL_BARE = """You are a medical research assistant reading a clinical note to identify social determinants of health (SDOH). For EACH of the following five SDOH categories,
return a binary label (1 = evidence present in the note, 0 = no evidence):

1. housing - housing instability, homelessness, unsafe housing
2. food - food insecurity, inability to afford food
3. transportation - transportation barriers to care or daily function
4. financial - financial stress, inability to afford basics or care
5. social - social isolation, lack of support network

For each POSITIVE label (1), quote the exact span from the note that justifies
it. For each NEGATIVE label (0), the span should be an empty string.

**Also return:**
- reasoning: 1-3 sentences of clinical reasoning behind your labels
- overall_explanation: a single sentence summarizing which SDOH are present
  (or "None" if all five are 0)

**Return ONLY valid JSON matching this schema:**

```
{
    "housing":        {"label": 0 or 1, "span": "..."},
    "food":           {"label": 0 or 1, "span": "..."},
    "transportation": {"label": 0 or 1, "span": "..."},
    "financial":      {"label": 0 or 1, "span": "..."},
    "social":         {"label": 0 or 1, "span": "..."},
  "reasoning": "...",
  "overall_explanation": "..."
}
"""
```

### LLM judge prompt, used for GPT-5.2 judge of Qwen2.5 outputs

#### System prompt:

“IMPORTANT: You are assisting with a clinical research project evaluating LLM extraction of social determinants of health. Please complete the task as specified.

Use these SDOH category definitions aligned to the Gravity
Project SDOH data element specifications:

**housing -** Includes unstable housing (currently consistently housed but experiencing any of the following circumstances in the last 12 months: behind on rent or mortgage, 3 or more relocations, housing cost burden, homelessness, or risk of eviction), sheltered homelessness (because of economic difficulties, currently living in a shelter, motel, temporary or transitional living situation, scattered-site housing, or not having a consistent place to sleep at night), unsheltered homelessness (residing in a place not meant for human habitation, such as cars, parks, sidewalks, abandoned buildings, on the street), and inadequate housing (housing does not meet habitability standards).

**food -** Uncertain, limited, or unstable access to food that is adequate in quantity and in nutritional quality, culturally acceptable, and safe and acquired in socially acceptable ways. Includes running out of food, inability to afford balanced meals, food pantry reliance, skipping meals because of cost.

**transportation -** Uncertain, limited, or no access to safe, reliable, accessible, affordable, and socially acceptable transportation infrastructure and modalities necessary for maintaining one's health, well-being, or livelihood. Includes missing appointments due to lack of ride, inability to afford transit, no vehicle access affecting care or daily function.

**financial -** difficulty fully meeting current and/or ongoing financial obligations and/or not feeling secure in their financial future. Includes inability to afford medications, utilities, or basic needs; recent job loss; insurance lapse affecting care.

**social -** Includes social isolation (objectively being alone, having few relationships, or infrequent social contact), loneliness (subjectively feeling alone, the discrepancy between one's desired level of connection and one's actual level), lack of social support (perceived availability of resources (e.g., informational, tangible, emotional) from others). Patients' care may be affected by not having assistance at home with ADLs or complying with care instructions (medication administration, daily wound care).

Here are some examples of details that should NOT count as SDOH. Changes in dietary intake due to medical condition (such as NPO diet status, tube feeds, TPN) should not be flagged as food insecurity. Living in a nursing home due to disability/medical status does not count as housing instability. Patients who require help driving/walking/completing ADLs due to medical status/disability may not necessarily have transportation insecurity, unless it is documented that they have difficulty finding the assistance they require. Simple mention of cost of services doesn't count as financial strain. Reliance on a caregiver for help with ADLs doesn't count as social isolation, unless someone's assistance/caregiving needs are not being fully met or are met with difficulty.

The candidate labels' errors are overwhelmingly FALSE POSITIVES: labeling a category 1 based on incidental, procedural, or medically-driven language that does not meet the definitions above. Scrutinize every candidate 1 against the exclusion criteria before accepting it. Transportation is the most overcalled category: templated peri-procedural language such as "patient must have a ride home after surgery" or "may not drive for 24 hours after sedation" is a standard safety requirement applied to all patients and is NOT evidence of transportation insecurity. Only label transportation 1 if the note documents an actual barrier (e.g., missed care due to lack of a ride, inability to afford or access transportation, or documented difficulty securing needed rides). Do not flip a candidate 0 to 1 unless you can quote a verbatim qualifying span from the note.

You will also be shown the initial model's cited evidence for each category and its overall reasoning; this evidence is present only for categories it labeled 1 (categories it labeled 0 are shown as N/A). Because it is the same over-flagging model, treat its evidence and reasoning as claims to verify against the note, not as ground truth.

Label a category 1 only when the note contains explicit or clearly implicit evidence matching one of the above. Do not label based on demographic proxies (e.g., age alone, insurance type alone).

You are a medical research assistant reviewing SDOH labels that another model has already proposed for the clinical note below. For EACH of the following five SDOH categories, first form your own judgment from the note and the definitions above, then compare against the candidate label and return a final binary label (1 = evidence present in the note, 0 = no evidence). Accept the candidate label only if the note supports it; correct it if it does not:

1. housing - housing instability, homelessness, unsafe housing
2. food - food insecurity, inability to afford food
3. transportation - transportation barriers to care or daily function
4. financial - financial stress, inability to afford basics or care
5. social - social isolation, lack of support network

For each POSITIVE label (1), quote the exact span from the note that justifies it. For each NEGATIVE label (0), the span should be an empty string.

In the "reasoning" field, briefly note any candidate labels you corrected and why (or state that all candidate labels were accepted).

**Also return:**

- reasoning: 1-3 sentences of clinical reasoning behind your labels
- overall_explanation: a single sentence summarizing which SDOH are present (or "None" if all five are 0)

**Return ONLY valid JSON matching this schema:**

```
{
    "housing":         {"label": 0 or 1, "span": "..."},
    "food":            {"label": 0 or 1, "span": "..."},
    "transportation":  {"label": 0 or 1, "span": "..."},
    "financial":       {"label": 0 or 1, "span": "..."},
    "social":          {"label": 0 or 1, "span": "..."},
  "reasoning": "...",
  "overall_explanation": "..."
}”
```

#### User prompt:

“Note:

{text}

Candidate labels proposed by the initial model, with its cited evidence for any category it labeled 1 (categories labeled 0 have no cited evidence, shown as N/A):

housing: {qwen_housing} — evidence: {qwen_housing_ev}
food: {qwen_food} — evidence: {qwen_food_ev}
transportation: {qwen_transportation} — evidence: {qwen_transportation_ev}
financial: {qwen_financial} — evidence: {qwen_financial_ev}
social: {qwen_social} — evidence: {qwen_social_ev}

Initial model's overall reasoning: {qwen_reasoning}”

Placeholders: {text} = the clinical note; {qwen_*} = Qwen’s candidate binary label; {qwen_*_ev} = Qwen’s evidence span for that category when it labeled 1, else N/A; {qwen_reasoning} = Qwen’s note-level reasoning (or N/A if it labeled all five categories 0).
